# Association between disenrollments from New York Organ Donor Registry, negative press coverage, and deceased donor kidney procurements

**DOI:** 10.64898/2026.12.30.26371770

**Authors:** Zachary Joseph, Miko Yu, Sumit Mohan

## Abstract

While deceased donor kidney transplantation has seen strong growth in the last decade, 2025 saw the first year-over-year decline in the number of kidney transplants since 2012. We hypothesized that this decline was related to increased scrutiny of the organ transplant system in the media and a resulting change in public sentiment towards organ donation among potential donors and their families. To test this hypothesis, we analyzed temporal trends in deceased donor kidney procurements and disenrollments from the organ donor registry in New York State. We found increasing rates of disenrollments since 2022 with spikes in disenrollments in several months across 2024 and 2025. While the number of kidney procurements increased steadily from 2022 onwards, procurements declined in mid-2025, which was associated with the largest spike in disenrollment. Disenrollment spikes were associated with negative news coverage of organ procurement, kidney allocation, and donor policy. These findings underscore the importance of building and maintaining public trust in the transplant system to ensure patients’ access to deceased donor transplantation.

## Background

Kidney transplantation is the optimal therapy for most patients with end-stage renal disease,^1^ and kidney transplantation in the United States predominantly utilizes organs recovered from deceased donors.^2^ As such, patients’ access to kidney transplantation requires efficient donation, procurement, and allocation of kidneys from deceased donors.

The number of deceased kidney donors has increased substantially in the last decade, reaching 15,937 in 2024.^2^ However, short term trends have been less encouraging, with the number of kidney procurements declining from mid-2024 onwards.^3–5^ Concerningly, this decline in procurements appears to associated with a decline in transplantation, with 2025 being the first year since 2012 with a year-over-year decline in the number of deceased donor kidney transplants performed.^3^

One potential contributing factor to the decline in kidney procurements is a change in willingness to donate among potential donors and families. Notably, recent stories in the national news media have highlighted flaws in the kidney procurement and allocation system,^6–9^ and a Congressional investigation into several Organ Procurement Organizations began in 2023.^10^ These events may have changed potential donors’ views of organ donation and may have impacted donation decisions.

To investigate this hypothesis, we performed a retrospective study of a potential proxy for public sentiment towards organ donation in our state: the number of individuals disenrolling from the state organ donor registry. Using this data, we identified events that served as potential catalysts for disenrollment and compared trends in disenrollments with trends in procurements.

## Methods

Data on the number of disenrollments from the New York State organ donor registry were obtained through a Freedom of Information Law (FOIL) request to the New York State Department of Health. Data was originally obtained as monthly counts of disenrollments subdivided by disenrollee county of residence from January 2018 to June 2026 but were processed into statewide counts from January 2022 to March 2026 to align with the availability of procurement data. Months with month-over-month increases in disenrollments of 40% or greater were identified, and a post hoc analysis of news media was performed to identify potential catalysts. Any views expressed herein are the authors and are not representative of the views of the New York State Department of Health or DonateLife New York State, the contractor for the New York State Organ Donor registry.

This study used data from the Scientific Registry of Transplant Recipients (SRTR). The SRTR data system includes data on all donor, waitlisted candidates, and transplant recipients in the United States, submitted by the members of the Organ Procurement and Transplantation Network (OPTN). The Health Resources and Services Administration (HRSA), US Department of Health and Human Services, provides oversight on the activities of the OPTN and SRTR contractors. Standard Analysis Files received in September 2026 were used. Monthly counts of kidneys procured for transplantation from donors with a home state listed as New York were calculated from the data. Kidneys recovered en bloc were treated as single recoveries in this study.

All research was conducted in accordance with the Declaration of Istanbul. This study was approved by the Columbia University Irving Medical Center Institutional Review Board. All statistical analysis was performed in Stata BE V19.

## Results

The number of disenrollments from the New York State Organ Donor increased by 250% from 2022 to 2025, with 6,191 disenrollments in 2022 and 22,190 disenrollments in 2025 (Fig. 1). Additionally, there were several abrupt increases in disenrollments in 2024 and 2025, characterized by large Month-over-Month (MoM) changes in disenrollments. These spikes occurred in August 2024 (58% increase MoM), October 2024 (56% increase MoM), January 2025 (44% increase MoM), April 2025 (40% increase MoM), and July 2025 (126% increase MoM).

**Figure 1:**
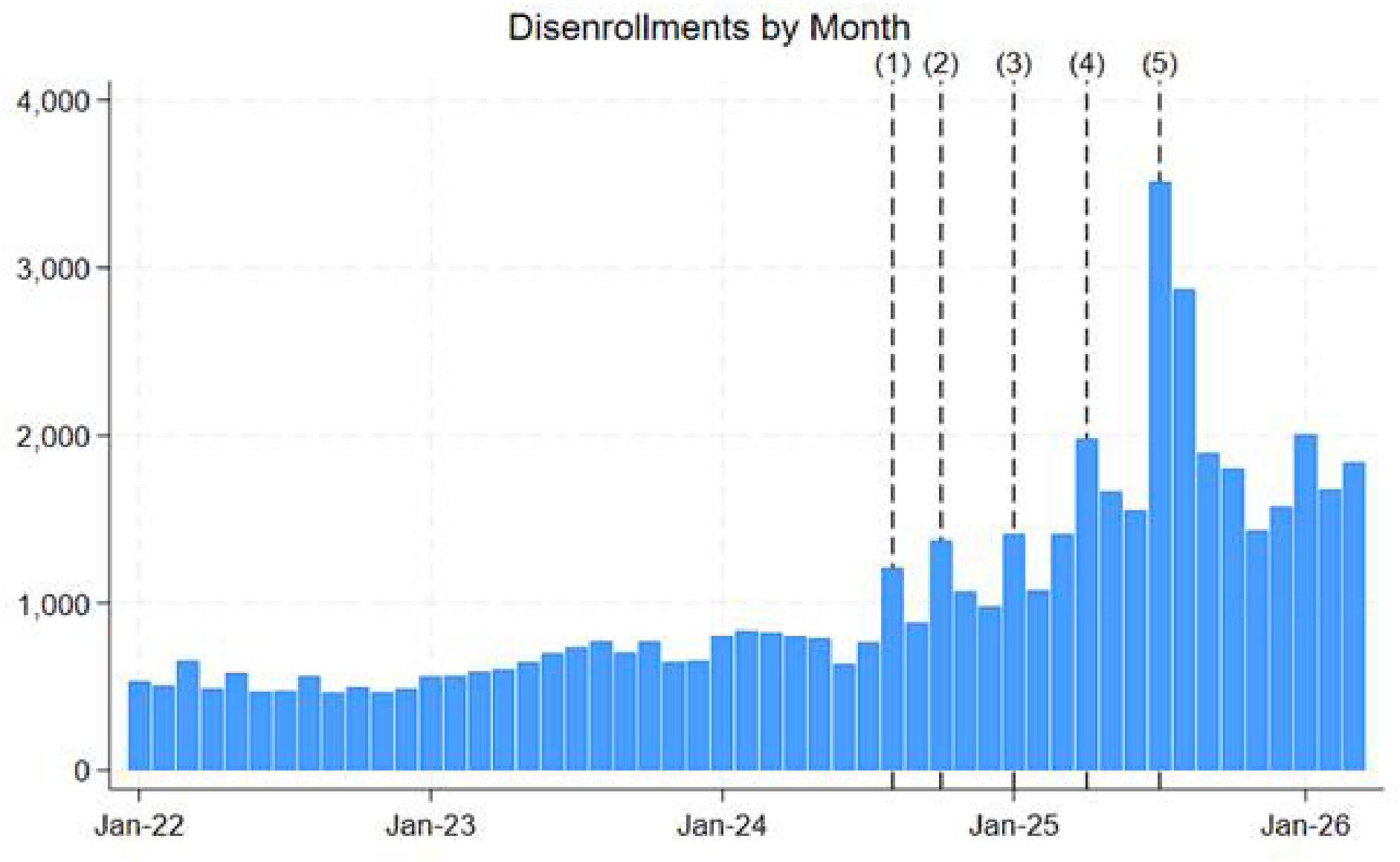
Disenrollments from the New York State Organ Donor Registry by Month. Monthly disenrollments increased from 2022 onwards, with notably spikes in several months in 2024 and 2025. Spikes occurred in August 2024 (1), October 2024 (2), January 2025 (3), April 2025 (4), and July 2025 (5).

In a post-hoc analysis, we identified potential catalyst events for disenrollments spikes. This included prominent news stories describing alleged inappropriate OPO behavior during deceased donor procurement (August 2024, July 2025),^6,8^ news stories critically describing the practice of allocation out of sequence (January 2025),^7^ an Op-Ed calling for expanding the criteria for allowable donors (July 2025),^9^ and news stories describing the increase in disenrollments and the difficulty of the disenrollment process (October 2024, March 2025).^11,12^

The number of kidneys procured for transplantation from deceased donors in New York increased through the study period, rising from 1,262 in 2022 to 1,538 in 2025 (Fig. 2), which was consistent with national trends.^2^ However, a notable drop in procurements occurred in mid-2025, with the number of kidneys procured for transplantation dropping from 164 in April 2025 to 91 in August 2025, which was temporally associated with the July 2025 spike in disenrollments. Monthly procurements increased rapidly after August, returning to pre-drop levels by January 2026.

**Figure 2:**
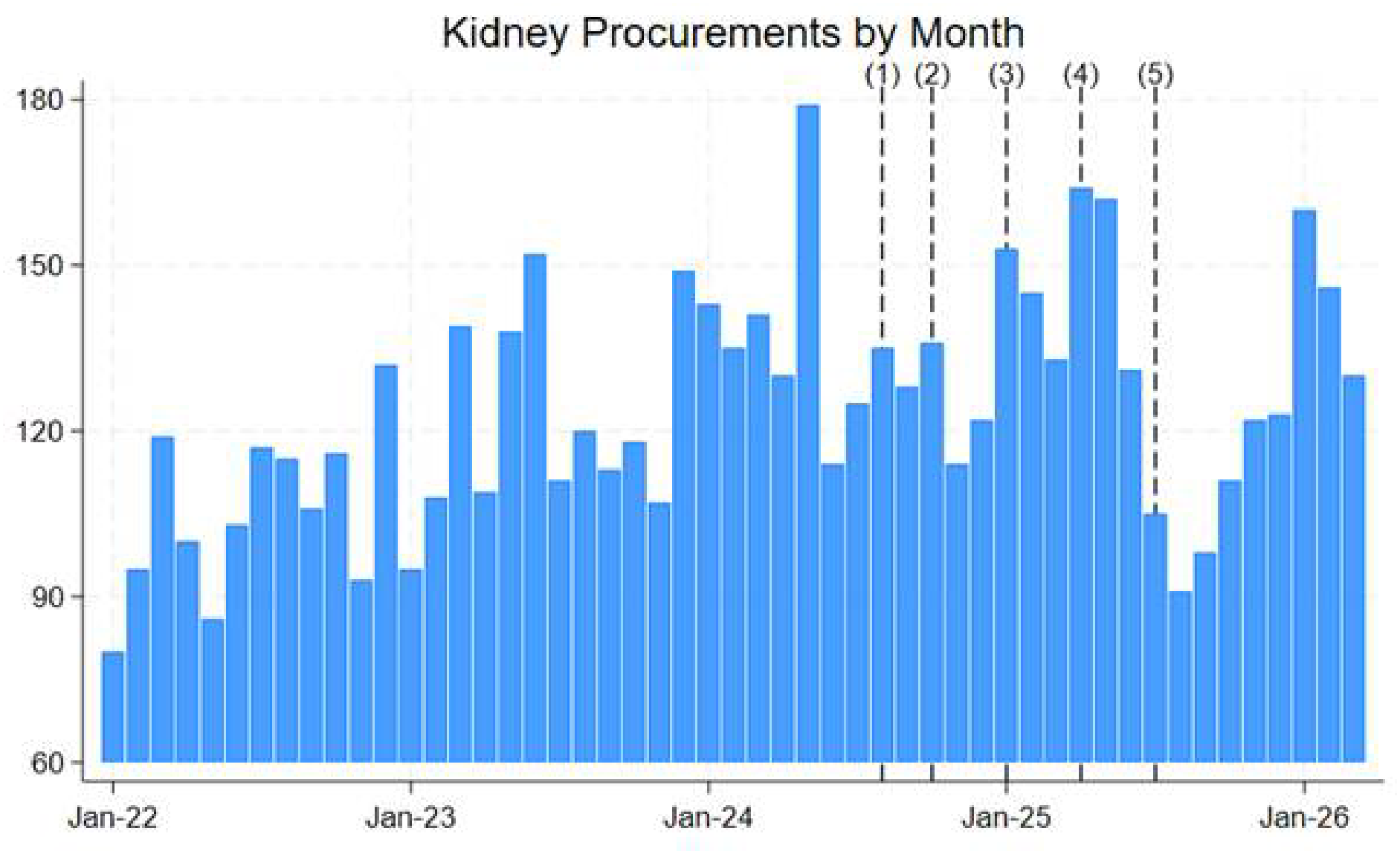
Kidney Procurements by Month. Monthly recoveries of kidneys from deceased donors whose home state was New York that were intended for transplantation increased steadily over the study period but declined abruptly in mid-2025. Spikes in disenrollments are annotated as in Figure 1.

## Discussion

In this study we investigated the hypothesis that recent negative press coverage of the organ transplantation system in the United States contributed to declines in kidney procurement by analyzing temporal trends in Organ Donor Registry disenrollments and kidney procurement data in New York State. We found that disenrollments gradually increased from 2022 to 2025 with “spikes” during some months in 2024 and 2025. These spikes were temporally associated with critical news coverage of the transplant system. The largest of these spikes occurred in July 2025 and coincided with a decline in procurements from New York State organ donors.

However, this decline was transient, as procurement volumes returned to normal levels within three months.

This analysis indicates that the number of disenrollments has increased since 2022 and remains elevated. However, the absolute number of disenrollments remains small relative to the state population, with the greatest number of disenrollments in a month being roughly 3,500 in July 2025. As such, the decline in kidney procurements in New York is unlikely to be caused by a significant reduction in the number of registered organ donors. However, as disenrollment is a high effort measure, disenrollees potentially represent only a fraction of individuals whose sentiment towards organ donation changed over the study period. Disenrollment count may be a proxy for larger changes in public sentiment, which may impact donation decisions.

This study has several limitations. First, it is retrospective, and thus it is unable to establish a causal relationship between negative press coverage and changes in disenrollment rates or from disenrollment rates to a decline in procurements. Further, our analysis assumes that disenrollment count is a valid proxy for sentiment towards organ donation, at least for a sizable segment of the pool of potential donors. This assumption, while plausible, requires validation.

Additionally, numerous other changes occurred during the study period, including changes in allocation out of sequence practices and in the number of drug overdose deaths, both of which have been linked to the nationwide decline in procurements.^4,5,13,14^ As such, the relative contributions of these factors on the decline in procurements remain unclear. Finally, our data was limited to New York and thus may not be reflective of dynamics in other parts of the United States.

With more than two thirds of kidney transplants in the United States using kidneys from deceased donors,^2^ patients’ continued access to kidney transplantation is reliant on public trust and participation in the organ donation system. This study’s findings of a temporal association between negative press coverage about the transplant system, disenrollments from an Organ Donor Registry, and declines in kidney procurement underscore the importance of building and maintaining public trust in the transplant system.

## Data Availability

All data produced in the present study are available upon reasonable request to the authors.

## Bibliography

1. Strohmaier S, Wallisch C, Kammer M, et al. Survival Benefit of First Single-Organ Deceased Donor Kidney Transplantation Compared With Long-term Dialysis Across Ages in Transplant-Eligible Patients With Kidney Failure. JAMA Netw Open. 2022;5(10):e2234971. doi:10.1001/jamanetworkopen.2022.34971

2. Lentine KL, Smith JM, Lyden GR, et al. OPTN/SRTR 2024 Annual Data Report: Kidney. Am J Transplant. 2026;26(8, Supplement 1):S22–S145. doi:10.1016/j.ajt.2026.05.719

3. Levan ML, Mattoo A, Husain SA, et al. Largest Year-on-Year Decline in Deceased Donation in United States History. Clin Transplant. 2026;40(5):e70574. doi:10.1111/ctr.70574

4. Sethi V, Purkayastha S, Liu H, et al. Drug overdose mortality decline and deceased donor transplantation in the United States. Am J Transplant. 2026;26(9):2194–2203. doi:10.1016/j.ajt.2026.05.715

5. Lin S, Delman AM, Martens GR, et al. Declining allocation out of sequence is associated with fewer kidneys recovered and transplanted. Am J Transplant. 2026;0(0). doi:10.1016/j.ajt.2026.09.020

6. Stein R. “Horrifying” mistake to take organs from a living person was averted, witnesses say. NPR. October 17, 2024. Accessed December 17, 2026. https://www.npr.org/sections/shots-health-news/2024/10/16/nx-s1-5113976/organ-transplantion-mistake-brain-dead-surgery-still-alive

7. Rosenthal BM, Hansen M, White J. Organ Transplant System ‘in Chaos’ as Waiting Lists Are Ignored. N Y Times. February 26, 2025. Accessed December 17, 2026. https://www.nytimes.com/interactive/2025/02/26/us/organ-transplants-waiting-list-skipped-patients.html

8. Rosenthal BM, Tate J. A Push for More Organ Transplants Is Putting Donors at Risk. N Y Times. July 20, 2025. Accessed December 17, 2026. https://www.nytimes.com/2025/07/20/us/organ-transplants-donors-alive.html

9. Jauhar S, Patel S, Smith D. Donor Organs Are Too Rare. We Need a New Definition of Death. N Y Times. July 30, 2025. Accessed November 2, 2026. https://www.nytimes.com/2025/07/30/opinion/organ-donors-death-definition.html

10. Grassley CE, Wyden R. Operation Transplant: Examining the Need for Oversight in the Organ Donation System. Published online June 10, 2025. Accessed November 2, 2026. https://www.grassley.senate.gov/imo/media/doc/operation_transplant_staff_report.pdf

11. People opt out of organ donation programs after reports of a man mistakenly declared dead. AP News. Accessed December 17, 2026. https://apnews.com/article/organ-donor-transplant-kentucky-8f42ad402445a91e981327abb009906c

12. Gounder C. Changes in organ donor status can fall through cracks in the system. CBS News. March 16, 2026. Accessed December 17, 2026. https://www.cbsnews.com/news/organ-donor-system-status-changes/

13. Husain SA, Gentry SE, Stewart D, Levan ML, Segev DL, Massie AB. Changes in Deceased Donor Kidney Recovery and Transplantation after Increased Regulatory Oversight of Allocation Out of Sequence. J Am Soc Nephrol JASN. 2026;37(3):582–584. doi:10.1681/ASN.0000001010

14. Stewart DE, Chiang TPY, Zeiser LB, et al. Associations between OPOs’ Responses to Scrutiny about Out of Sequence Allocation and Changes in Deceased Donor Kidney Transplantation. Am J Transplant. 2026;0(0). doi:10.1016/j.ajt.2026.10.003

